# Community Health Worker Deployment, Home Visits, and Child Survival: Experimental Evidence per Population Served per CHW

**DOI:** 10.64898/2026.12.08.26369984

**Authors:** James Allen, Emily Treleaven, Kassoum Kayentao, Amadou Beydi Cissé, Arsène Brunelle Sandie, Caroline Whidden, Mohamed Berthé, Youssouf Coulibaly, Ari Johnson

## Abstract

**Background:** To assess whether the effect of proactive home visits on under-five mortality varies by the population served per community health worker (CHW).

**Methods:** We conducted a heterogeneity analysis of de-identified data from a three-year cluster randomized controlled trial in rural Mali comparing proactive home visits with fixed-site community-based care delivered by professional, supervised CHWs. We estimated time-updated Poisson regression models to assess heterogeneous treatment effects across multiple thresholds of population-to-CHW and household-to-CHW ratios and performed multiple robustness analyses.

**Results:** Proactive CHW home visits reduced under-five mortality observed in clusters corresponding to approximately the top decile of population-to-CHW (900:1) and household-to-CHW (140:1) ratios. Among clusters with ≥900 people per CHW, mortality was higher in control clusters (IRR: 1.31; 95% CI: 1.03–1.67), while this excess risk was attenuated in intervention clusters (interaction IRR: 0.72; 95% CI: 0.51–1.03). This implied an estimated 24% lower mortality rate among high-ratio clusters assigned to proactive home visits rather than fixed-site village CHW care (IRR: 0.76; 95% CI: 0.55–1.04), corresponding to 3.83 fewer deaths per 1000 child-years. No significant heterogeneity was detected at lower population-to-CHW thresholds or when using baseline population size alone.

**Conclusions:** The effectiveness of proactive home visits by CHWs varied by the population served per CHW. Proactive outreach may mitigate mortality risks in communities where CHWs serve larger populations, suggesting that target population per CHW and service-delivery model should be considered jointly, especially in resource-constrained and fragile settings.

**Registration:** ClinicalTrials.gov NCT02694055

## Background

Community health workers (CHWs) play a central role in expanding access to essential primary health services in low-resource and crisis-affected settings. Evidence from multiple contexts indicates that CHW programmes can contribute to reductions in neonatal, infant and under-five mortality by improving early detection and treatment of common childhood illnesses and strengthening links between households and the health system [1–6]. In Mali and other settings, one particularly successful approach is proactive community case management, whereby professional (paid, supervised, integrated) CHWs ensure access to care without fees, conduct regular home visits to identify illness early, provide doorstep care or referral, and evacuate patients with severe illness to upgraded primary care clinics [7,8]. However, evidence on the relative effectiveness of proactive home visits compared with fixed-site village-based CHW services under different intervention design features remains limited, particularly in fragile and conflict-affected environments [9,10].

A recent cluster-randomized trial in Mali found large declines—63%—in under-five mortality across all study communities, likely due to user fee removal, professional CHWs, and upgraded primary care in both treatment arms [8,11,12]. The trial did not detect differences in child mortality between clusters receiving CHW proactive home visits versus fixed-site village-based CHW care—that is, when care provided by professional CHWs was delivered through routine household visits rather than from fixed community sites within village-clusters—nor heterogeneous treatment effects on child mortality by cluster population size at baseline [8,11]. However, the study did not test for differences by the population served per CHW, which may be an important source of variation in outcomes across clusters.

A central but underexamined question for CHW programmes is how programme effectiveness depends on the target population per CHW, and how this might vary by other program factors, including service delivery model. This gap is evident in the integrated community case management (iCCM) literature: a 2021 Cochrane review found that no credible studies reported catchment populations by CHWs, leaving its role in mediating effectiveness largely unknown [10]. WHO guidance recommends that CHW programmes determine target population size using context-specific criteria, including expected workload, service package, time requirements, geography, mobility, safety and available resources. However, because the certainty of evidence on target population size remains very low, there is limited empirical guidance on how the population served per CHW affects programme performance [13].

In practice, CHW programmes often operate under large variation in population-to-CHW ratios due to demographic differences and imperfect population estimates used for staffing [3,14]. Such variation may have different implications for different service delivery models. In areas where CHWs serve smaller populations, fixed-site village services may already be accessible, limiting the added value of home visits. Conversely, where CHWs serve large populations, proactive outreach may be particularly important for maintaining timely access to care.

This study examines whether the effectiveness of proactive CHW home visits on under-five mortality varies by the population served per CHW. We conduct a secondary analysis of the primary outcome of a three-year cluster-randomized controlled trial in rural Mali comparing proactive home visits with fixed site village CHW care. Leveraging panel household survey data linked to administrative CHW staffing records, we construct baseline measures of population-to-CHW and household-to-CHW ratios at the cluster level. This study contributes important evidence on whether the population served per CHW modifies the effect of proactive home visits on all-cause under-five mortality, addressing an evidence gap directly relevant to CHW deployment and target population per CHW decisions.

## Methods

### Study Design and Sample

This study is a secondary analysis of data from the Trial of Proactive Community Case Management to Reduce Child Mortality (ProCCM), a two-arm, parallel, unmasked cluster-randomized controlled trial implemented by Muso from February 2017 to January 2020 in rural Bankass district, central Mali. The trial was registered with ClinicalTrials.gov (NCT02694055) on 26 February 2016 [15]. The three-year trial was designed to evaluate the effectiveness of proactive case detection through regular home visits by CHWs compared with fixed-site village CHW services on under-five mortality (primary outcome) and a set of secondary maternal, child, and reproductive health outcomes. Briefly, village clusters were randomized 1:1 via a computer-generated scheme by an investigator in the United States who had no contact with study implementation in a stratified scheme based on distance to the nearest health facility (<1, 1-5, >5 kilometers) to receive either CHWs engaged in proactive case detection through home visits (intervention) or CHWs providing care at a fixed site within the village-cluster (control). Trial statisticians were masked to cluster allocation until the end of the trial. The trial followed an open-cohort design, enrolling all women aged 15 to 49 years in an annual survey as they became eligible.

Professional CHWs in both arms were trained, salaried, supervised and integrated into the public sector health system where all user fees were removed for all levels of care [15]. Additional details on the intervention, comparator, and study implementation; study design, including randomization procedures; and outcome measurement and primary analytic specifications, are described in the published protocol and primary outcome analysis (including the trial statistical analysis plan) [11,15]. Due to armed conflict that escalated in the trial area during the study period, six clusters were lost to follow-up during the trial [11]. The present analysis was not pre-specified in the published trial protocol or statistical analysis plan and should therefore be considered exploratory.

The present analysis focuses on variation in population-to-CHW ratios across clusters and whether this variation modifies the effect of proactive home visits on under-five mortality. Ratios varied partly because village-clusters differ in population. Additionally, before baseline, Muso used pre-baseline population projections from national estimates to target approximately 700 people per CHW, in line with Mali’s Ministry of Health policy, but differences between these pre-baseline projections and actual baseline population—measured in a subsequent high-fidelity baseline census—created unexpected variation in realized population per CHW. As a result, baseline population does not perfectly predict CHW assignment (Appendix S1), allowing us to examine heterogeneity by population-to-CHW ratios.

### Data Collection, Sample, and Measures

This secondary analysis draws on two primary data sources: (i) household panel surveys conducted as part of the ProCCM Trial, and (ii) administrative records from Muso on CHW deployment.

Household panel surveys were administered approximately annually across four waves, beginning before intervention launch (December 2016) and ending with the third follow-up in April 2020. In each round, all households within study clusters were eligible for a survey of its household roster and characteristics; trained enumerators updated household rosters to document births, deaths, migration, and other changes in composition. At baseline, women ages 15 to 49 were eligible to complete additional survey modules covering socio-demographic characteristics and reproductive, maternal, and child health measures. At each follow-up wave, previously enrolled women and newly eligible women ages 15 to 49 were eligible to complete these modules including a full birth history. Response rates were high, with approximately 98% of households surveyed at baseline and similarly high response rates at follow-up. These procedures generated near-census coverage of the study population over the trial period. Children’s vital status, date of birth, date of death (if applicable), and sex were obtained from the full birth histories and used to estimate under-five mortality, supplemented by the household roster if necessary. The analytical data were de-identified before secondary analysis.

Administrative records from Muso were used to measure CHW staffing levels, including the number of CHWs assigned to each cluster throughout the trial period. Since baseline household surveys achieved near-census coverage, cluster-level population was calculated by aggregating all individuals enumerated in the baseline household rosters. The population-to-CHW ratio defined as baseline population in each cluster divided by the number of CHWs assigned to that cluster. In 21 out of 137 clusters, CHWs were assigned to more than one small, nearby clusters; we counted the CHW as one and check for robustness when excluding these clusters. We used baseline population-to-CHW ratios as an empirical measure of the population served per CHW, a central consideration CHW programmes, and also estimated an alternative household-to-CHW ratio using the baseline household count. Variation in these measures arose from differences in cluster population size, discrepancies between pre-baseline population estimates used for staffing and the actual baseline census and, implementation practicalities related to cluster distances and geography.

All observations included in the trial’s primary endpoint analysis of under-five mortality [11] are included in the present analysis. This includes live births to women participating in any wave of the household survey. Children are considered at risk of death beginning at their date of birth, the start of the trial for those born before the baseline survey, or the interview date in which they are first reported as present in the household. Children are lost to follow up (LTFU) when the household could not be located in a subsequent household survey and no member of the household was available to participate. Children are right censored at the end of the trial, their fifth birthday, or when LTFU, depending on which occurred first. No outcome or covariate data in this analysis were missing. Full details for the trial sample size calculation are found in the protocol and primary endpoint analysis [11,15].

### Statistical Analysis

The analysis follows the original ProCCM Trial analytic approach, using the same primary outcome definition for all-cause under-five mortality and covariate adjustments, and extending it with a policy-motivated assessment of heterogeneous effects by population-to-CHW ratio. Following the original trial, under-five mortality was analysed using a time-updated Poisson regression model at the child-month level to estimate incidence rate ratios (IRRs) with an intention-to-treat approach. All models adjusted for child age (months), sex of the child, and household distance to the nearest primary health centre (> 5 km versus ≤ 5 km), consistent with the primary trial specification [11].

We examined heterogeneity by interacting treatment assignment with indicators for clusters above selected cutoff in population-to-CHW, including the Government of Mali’s target population-to-CHW ratio of approximately 700:1 and an upper-tail threshold of 900 people per CHW, and household-to-CHW ratios. All models used robust standard errors clustered at the village-cluster level and report IRRs with 95% confidence intervals. We also conducted heterogeneity analyses using baseline population cutoffs to assess whether community size alone could explain the results, and tested robustness to using the pre-specified per-protocol specification, excluding outlier clusters, and continuous linear and quadratic interaction models.

### Ethical approval

Ethical approval for the original trial was granted by the Ethics Committee of the Faculty of Medicine, Pharmacy and Dentistry at the University of Sciences, Technics, and Technologies of Bamako, Mali (2016/03/CE/FMPOS). Secondary analysis of the trial data was exempted from ethical approval by the University of California, San Francisco and approved by the Observational/Interventions Research Ethics Committee at the London School of Hygiene and Tropical Medicine (Ref: 13832). All participants gave written informed consent for each annual household and women’s survey. The trial was externally monitored by Pharmalys, a clinical research associate. An independent Data Safety and Monitoring Board oversaw participant safety and interim analyses.

## Results

The analytical sample included all 137 village-clusters in the ProCCM Trial, which had complete data on CHW staffing, contributing a total of 635 644 child-month observations from 31 587 children under five years of age. In the control arm, the primary outcome of all-cause under-five mortality had a mean of 0.00269 indicating 2.69 deaths per 1,000 child-month observations. Baseline characteristics of clusters and households were similar across intervention and control arms, as reported in the original trial. Sample summary statistics of cluster-level baseline population, population-to-CHW ratio and households-to-CHW ratio are provided in Table 1. Across the 137 clusters, population-to-CHW ratios averaged 501 people per CHW and ranged from 101 at the 10th percentile to 833 at the 90th percentile (Table 1), representing substantial variation in the population-to-CHW across clusters. Additionally, population-to-CHW ratios were not correlated with either continuous distance to the nearest health facility or the prespecified >5 km distance indicator, reducing concern that geographic remoteness is driving the observed heterogeneity.

**Table 1:** Summary statistics at village-cluster level for measures of baseline population, population-to-CHW ratio and households-to-CHW ratio (N=137).

| **VARIABLES** | **Mean** | **SD** | **10<sup>th</sup> ptile** | **25<sup>th</sup> ptile** | **50<sup>th</sup> ptile** | **75<sup>th</sup> ptile** | **90<sup>th</sup> ptile** |
|---|---|---|---|---|---|---|---|
| **Baseline Population (Pop)** | 692.5 | 554.0 | 119 | 257 | 513 | 1005 | 1542 |
| **Population-to-CHW ratio (Pop:CHW)** | 501.2 | 289.7 | 101 | 255 | 479 | 707 | 833 |
| **Households to CHW ratio (Hhs:CHW)** | 82.1 | 46.3 | 18 | 45 | 85 | 117 | 132 |

\*Table reports summary statistics at the village-cluster level. Baseline population and household counts were measured using the baseline household census. Population-to-CHW and household-to-CHW ratios were calculated by dividing each cluster’s baseline population and household count, res by the number of CHWs assigned to that cluster. CHW: community health worker.

Heterogeneous effects of proactive home visits were examined across policy-relevant cutoffs in the cluster-level population-to-CHW ratio, spanning the observed distribution from 400 to 900 people per CHW (Table 2; Figure 1). At the highest cutoff of ≥900 people per CHW, under-five mortality was higher in control clusters (IRR: 1.31; 95% CI: 1.03–1.67), while this excess risk was attenuated in intervention clusters (interaction IRR: 0.72; 95% CI: 0.51–1.03). Among clusters with ≥900 people per CHW, proactive home visits were associated with an estimated 24% lower mortality rate than fixed-site village CHW care (IRR: 0.76; 95% CI: 0.55–1.04, post-estimation treatment effect for clusters with ≥900 people per CHW), corresponding to an adjusted rate difference of 3.83 fewer deaths per 1000 child-years (95% CI: 0.55 more to 8.21 fewer).

**Figure 1:**
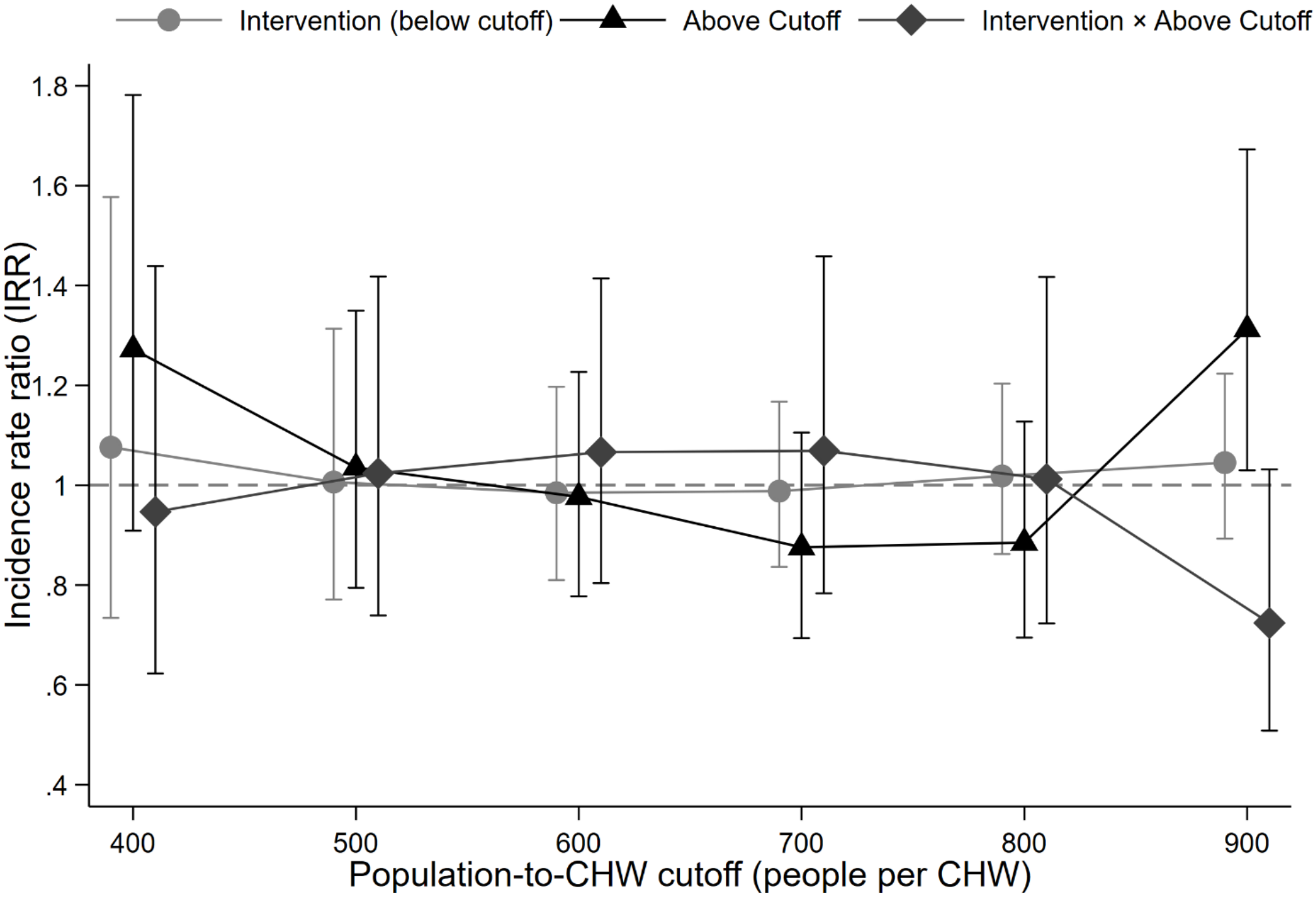
Incidence rate ratios for under-five mortality by population-to-CHW cutoff. *Figure reports coefficients from Poisson regressions of under-five mortality on listed variables, with points showing incidence rate ratios (IRRs) and bars showing 95% confidence intervals. The horizontal dashed line indicates an incidence rate ratio of 1. “Intervention (below cutoff)” shows the effect of proactive home visits relative to fixed-site village-based CHW care among clusters below each population-to-CHW cutoff. “Above Cutoff” shows the mortality rate in fixed-site CHW clusters above each cutoff relative to those below it. “Intervention × Above Cutoff” shows whether the above-cutoff association differs in intervention clusters. All regressions include controls for child age, sex and household distance to the nearest primary health centre and estimate robust standard errors clustered at village level, following the primary trial specification.

**Table 2:** Effects of proactive home visits (intervention) by cluster’s population-to-CHW ratio.

| **VARIABLES** | **≥400 pop per CHW** | **≥500 pop per CHW** | **≥600 pop per CHW** | **≥700 pop per CHW** | **≥800 pop per CHW** | **≥900 pop per CHW** |
|---|---|---|---|---|---|---|
| **Intervention** | 1.08 | 1.01 | 0.98 | 0.99 | 1.02 | 1.05 |
|  | (0.73-1.58) | (0.77-1.31) | (0.81-1.20) | (0.84-1.17) | (0.86-1.20) | (0.89-1.22) |
| **Above Cutoff** | 1.27 | 1.04 | 0.98 | 0.88 | 0.89 | 1.31** |
|  | (0.91-1.78) | (0.79-1.35) | (0.78-1.23) | (0.69-1.11) | (0.69-1.13) | (1.03-1.67) |
| **Intervention x Above Cutoff** | 0.95 | 1.02 | 1.07 | 1.07 | 1.01 | 0.72* |
|  | (0.62-1.44) | (0.74-1.42) | (0.80-1.41) | (0.78-1.46) | (0.72-1.42) | (0.51-1.03) |
| **Observations** | 635,644 | 635,644 | 635,644 | 635,644 | 635,644 | 635,644 |
| **Share above cutoff** | 88.2% | 78.2% | 61.9% | 43.7% | 25.1% | 9.6% |

**\***Table reports a Poisson regression of under-five mortality on listed variables with coefficients reported as incidence rate ratios (IRRs) with 95% confidence intervals. Thus coefficients>1 indicate a higher rate of under-five mortality if the indicator=1 relative to indicator=0, and vice versa. Column headings indicate the population-to-CHW ratio cutoff used to define the above-threshold group. Intervention is an indicator=1 if the cluster randomly received proactive case detection home visits, and =0 if received fixed-site village-based care. Above Cutoff is an indicator=1 if the cluster is at or above the cutoff in the column heading, and =0 otherwise. Their product Intervention x Above Cutoff is the interaction term. All regressions include controls for child age, sex and household distance to the nearest primary health centre and estimate robust standard errors clustered at village level, following the primary trial specification. Significance: \*\*\* p<0.01, \*\* p<0.05, \* p<0.1.

No statistically significant heterogeneity was detected at lower population-to-CHW thresholds. A secondary analysis defining cutoffs with the ratio of households per CHW, a related and potentially more operational measure of CHW coverage, produced a similar pattern: at ≥140 households per CHW, the interaction between proactive home visits and the above-threshold indicator was 0.67 (95% CI: 0.46–0.97), and the implied treatment-effect IRR among above-threshold clusters was 0.70 (95% CI: 0.50–1.00) (Table 3, Figure 2).

**Figure 2:**
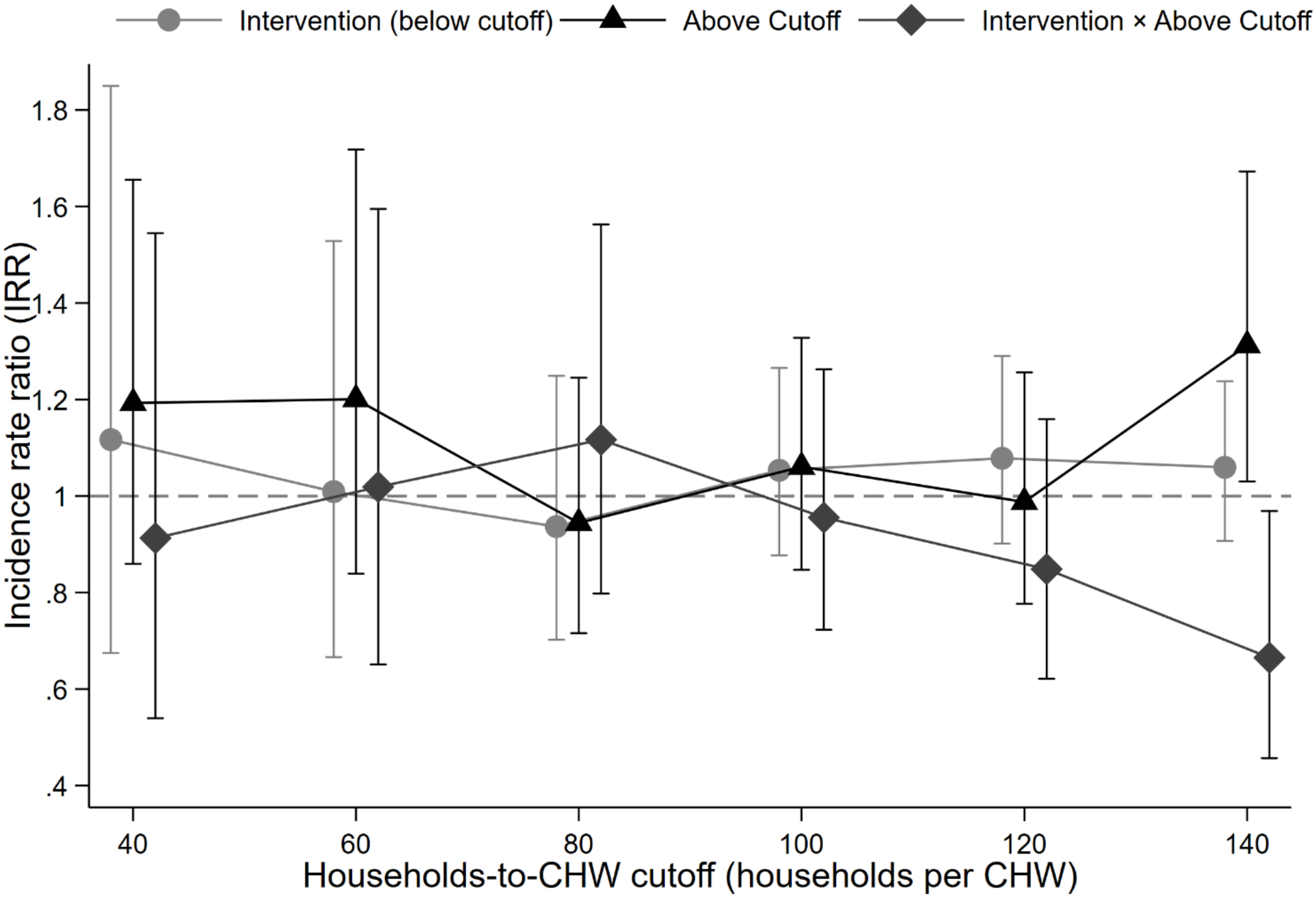
Incidence rate ratios for under-five mortality by households-to-CHW cutoff. *Figure reports coefficients from Poisson regressions of under-five mortality on listed variables, with points showing incidence rate ratios (IRRs) and bars showing 95% confidence intervals. The horizontal dashed line indicates an incidence rate ratio of 1. “Intervention (below cutoff)” shows the effect of proactive home visits relative to fixed-site village-based CHW care among clusters below each households-to-CHW cutoff. “Above Cutoff” shows the mortality rate in fixed-site CHW clusters above each cutoff relative to those below it. “Intervention × Above Cutoff” shows whether the above-cutoff association differs in intervention clusters. All regressions include controls for child age, sex and household distance to the nearest primary health centre and estimate robust standard errors clustered at village level, following the primary trial specification.

**Table 3:**
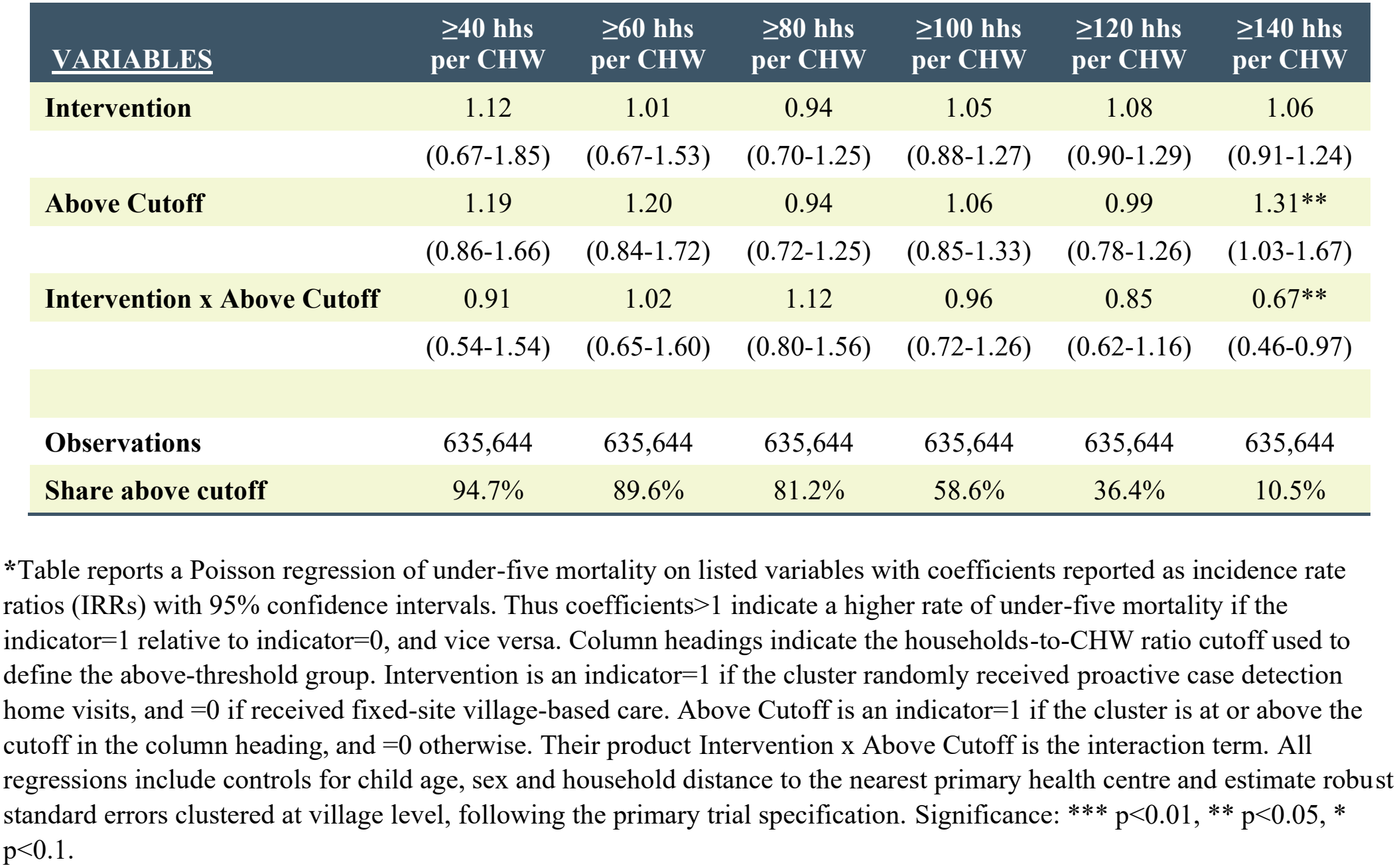
Effects of proactive home visits (intervention) by cluster’s households-to-CHW ratio.

| **VARIABLES** | **≥40 hhs per CHW** | **≥60 hhs per CHW** | **≥80 hhs per CHW** | **≥100 hhs per CHW** | **≥120 hhs per CHW** | **≥140 hhs per CHW** |
|---|---|---|---|---|---|---|
| **Intervention** | 1.12 | 1.01 | 0.94 | 1.05 | 1.08 | 1.06 |
|  | (0.67-1.85) | (0.67-1.53) | (0.70-1.25) | (0.88-1.27) | (0.90-1.29) | (0.91-1.24) |
| **Above Cutoff** | 1.19 | 1.20 | 0.94 | 1.06 | 0.99 | 1.31** |
|  | (0.86-1.66) | (0.84-1.72) | (0.72-1.25) | (0.85-1.33) | (0.78-1.26) | (1.03-1.67) |
| **Intervention x Above Cutoff** | 0.91 | 1.02 | 1.12 | 0.96 | 0.85 | 0.67** |
|  | (0.54-1.54) | (0.65-1.60) | (0.80-1.56) | (0.72-1.26) | (0.62-1.16) | (0.46-0.97) |
| **Observations** | 635,644 | 635,644 | 635,644 | 635,644 | 635,644 | 635,644 |
| **Share above cutoff** | 94.7% | 89.6% | 81.2% | 58.6% | 36.4% | 10.5% |

**\***Table reports a Poisson regression of under-five mortality on listed variables with coefficients reported as incidence rate ratios (IRRs) with 95% confidence intervals. Thus coefficients>1 indicate a higher rate of under-five mortality if the indicator=1 relative to indicator=0, and vice versa. Column headings indicate the households-to-CHW ratio cutoff used to define the above-threshold group. Intervention is an indicator=1 if the cluster randomly received proactive case detection home visits, and =0 if received fixed-site village-based care. Above Cutoff is an indicator=1 if the cluster is at or above the cutoff in the column heading, and =0 otherwise. Their product Intervention x Above Cutoff is the interaction term. All regressions include controls for child age, sex and household distance to the nearest primary health centre and estimate robust standard errors clustered at village level, following the primary trial specification. Significance: \*\*\* p<0.01, \*\* p<0.05, \* p<0.1.

Diagnostic analyses suggested that these patterns were not driven by baseline community size or geographic remoteness. Models defining cutoffs with baseline population alone showed no statistically significant treatment heterogeneity (Table S1). The main upper-tail findings were also robust to the pre-specified per-protocol specification and to excluding highly populated clusters assigned more than three CHWs or clusters with unusually large population-to-CHW ratios (Tables S2-S4). Continuous linear and quadratic interaction models did not detect statistically significant heterogeneity. (Table S5).

## Discussion

This study examined whether the effectiveness of proactive home visits by professional CHWs varies by the population served per CHW in rural, conflict-affected Mali. Although the trial’s primary endpoint analysis found no average difference in under-five mortality between proactive home visits and fixed-site village-based CHW care [11], our analysis suggests that this result masks heterogeneity at the upper tail of the population-to-CHW distribution. In clusters with ≥900 people per CHW, proactive home visits were associated with an estimated 24% lower mortality rate than fixed-site village CHW care, corresponding to 3.83 fewer deaths per 1000 child-years. No comparable heterogeneity was detected at lower cutoffs or when using baseline population size alone. Together, these findings imply that proactive outreach may partially offset the disadvantages of fixed-site village-based care when CHWs serve larger populations.

Three potential mechanisms, informed by the trial’s process evaluation [12], may explain why proactive home visits appear most beneficial where CHWs serve larger populations. First, larger catchment populations may be more geographically dispersed, increasing travel time to reach CHWs at fixed sites, causing modest increases in travel distance that could delay care-seeking for childhood illness where transport options are limited [16–18]. Proactive home visits may mitigate these distance and indirect cost barriers by bringing services directly to households [16]. Second, information and trust may diffuse less completely across larger populations. Because CHW programmes often rely on neighbours’ recommendations and local social networks to build awareness of and confidence in CHW services, proactive home visits may help CHWs reach households that might otherwise remain outside these networks. Third, CHWs serving larger populations may be more frequently called away from their fixed sites to respond to or evacuate urgent cases, plausibly making service availability at fixed sites less predictable. Consistent with process evaluation evidence that home visits enabled patients to access care, CHWs to deliver care, and both groups to build mutual trust, shared expectations, and social networks [12], it is plausible that home visits alleviate these constraints most where CHWs serve larger populations.

The policy relevance of these findings is particularly salient for low- and middle-income countries facing chronic shortages of frontline health workers [13], especially amid the contraction of overseas development assistance. Yet, the *WHO Guideline on Health Policy and System Support to Optimize Community Health Worker Programmes* found “a near-absolute absence of evidence” regarding population target size—leaving little to guide constrained national programmes—and concluded “further research is needed on CHW workflow for community engagement and care, including to measure the effect of home visits and in-home care by CHWs on access to care and mortality” [19]. While our findings do not identify an optimal target population per CHW, they do suggest that target population decisions should be considered jointly with service-delivery model, CHW workflow, geography, CHW time constraints and barriers to household care-seeking. This interpretation is consistent with WHO guidance, which recommends that target population size be determined using context-specific criteria rather than a single universal threshold—and that CHWs themselves participate in determining target populations [13].

In rural Mali, our results suggest that proactive outreach may offer a complementary strategy in areas where CHWs serve larger populations. Proactive home visits have already been shown to increase early and complete antenatal care compared to a fixed-site approach [20]. Using trial costing estimates from Lin et al. (manuscript under review, 2026), proactive home visits cost approximately US$1.72 more per participant-year relative to fixed-site village CHW care. Applied to the estimated mortality reduction in clusters with ≥900 people per CHW, this implies an approximate incremental cost-effectiveness ratio (ICER) of US$450 per under-five death averted when the trial-wide incremental cost per participant-year is applied to under-five child-years. A more conservative programme-cost scenario, applying incremental costs to the full population served while counting only under-five mortality benefits, gives an ICER of approximately US$2,470 per under-five death averted, since under-fives accounted for 18.2% of active participant-years. Both estimates assume that incremental costs are similar across age groups and cluster types, and the conservative estimate excludes potential benefits for other age groups (see Appendix S4 for details). This suggests that proactive home visits may offer substantial value in areas of Mali where CHWs serve larger populations.

Several limitations warrant consideration. First, although the underlying trial design supports causal inference, this heterogeneity analysis was exploratory and not pre-specified in the trial protocol. Second, estimates at the highest population-to-CHW threshold are based on a small share of clusters and should be interpreted cautiously, underscoring the need for evidence from larger samples. Third, population-to-CHW ratios were calculated using baseline cluster population and assigned CHWs, and therefore do not capture migration, temporary displacement, CHW absences or temporary relocation, or unequal distribution of households across CHWs within clusters, some of which was induced by armed conflict in the trial area. Fourth, this study did not examine CHWs’ perceptions or experiences of their population size, workload or workflow, and it is possible that a proactive home visits with high population-to-CHW ratios place too heavy a workload on CHWs; therefore, CHWs should be involved in decisions about their work, including target population size. Fifth, the analysis did not examine secondary trial endpoints related to access to care or disease-specific pathways, given the absence of cause-of-death data. Finally, the study was conducted in a context characterized by professional CHWs, removal of user fees and substantial health system strengthening in both treatment arms, which may limit generalizability, even as the conflict-affected setting enhances relevance for other fragile contexts. The population density pattern in the study sites is one of dense villages, separated by large distances. Thus, the precise population-to-CHW ratio threshold at which proactive home visits affect under-five mortality may differ in contexts with different population density patterns, epidemiologic profiles, or health system capacity.

## Conclusions

In conclusion, our study suggests that the effectiveness of proactive home visits by CHWs depends in part on staffing density. While proactive outreach does not reduce under-five mortality on average relative to fixed-site village care, it appears to confer meaningful benefits in communities where CHWs serve larger populations. These findings underscore the importance of tailoring community health service models to local capacity constraints and highlight the potential role of proactive strategies in strengthening primary health care delivery in fragile and resource-limited settings.

## Ethics statement

Ethical approval for the original trial was granted by the Ethics Committee of the Faculty of Medicine, Pharmacy and Dentistry at the University of Sciences, Technics, and Technologies of Bamako, Mali (2016/03/CE/FMPOS). Secondary analysis of the trial data was exempted from ethical approval by the Institutional Review Board of the University of California, San Francisco, United States (Ref: 154824) and approved by the Observational/Interventions Research Ethics Committee at the London School of Hygiene and Tropical Medicine, England (Ref: 13832). All participants gave written informed consent for each annual household and women’s survey. The analytical data were de-identified before secondary analysis. The trial was externally monitored by Pharmalys, a clinical research associate. An independent Data Safety and Monitoring Board oversaw participant safety and interim analyses.

## Data availability

De-identified household survey panel data are available to external researchers upon reasonable request to Muso, by contacting Arsène Sandie;

## Authorship contributions

JA analysed the data, generated data visualizations, and wrote the first draft of the manuscript. ET validated the data and provided data management support and input on the statistical methods for the analysis. ADJ and CW contributed additional writing. All authors helped interpret results and/or edited the manuscript directly. All authors reviewed and approved the final version for publication.

## AI use statement

During manuscript preparation, the authors used ChatGPT (OpenAI; web application, accessed 2025–2026, model GPT-4) to suggest improvements to the clarity, concision and organization of the text, including the presentation of methods and findings, and to independently verify the cost-effectiveness calculations. The authors reviewed, revised and verified all AI-assisted content and take full responsibility for the accuracy and integrity of the manuscript.

## Acknowledgements

The ProCCM trial was led by Ari Johnson & Kassoum Kayentao (Co-PIs), along with Jenny Liu, Emily Treleaven, Caroline Whidden, and Saibou Doumbia. The ProCCM Trial Group thanks Amadou Beydi Cisse, Djoumé Diakité, Aly Diop, Mahamadou Guindo, Youssouf Keita, Brahima Mamadou Kone, Naimatou Kone, Aminata dite Nene Konipo, Seydou Sidibé, Saibou Tembely, Mohamed Bana Traoré, Mahamadou Sogoba, Yacouba Samaké, Lamine Guindo, Idrissa Kamara, Mohamed Sylla, Matt Britton, Jane Yang, Boni Ale, Belco Poudiougou, Sergio Bautista Arredondo, David Boettiger, Rakesh Ghosh, Nancy Padian, Tracy Lin, Calvin Chiu, Faith Cole, Sasha Rozenshteyn, Hailey Zuverink, Emily Richard, Michael Fay, and partners at Medic Mobile, IC4D, Mass Design Group and the national, regional, and district health offices of the Malian government. Jennifer Mamer provided additional research assistance for this secondary analysis. Finally, we thank the health workers and their supervisors in the trial area, and the communities of Bankass, Mali, for their partnership.

## Patient and Public Involvement

Patients or the public were not involved in the design, or conduct, or reporting, or dissemination plans of this analysis of ProCCM Trial data. Patients and the public were involved in the ProCCM Trial as follows. The trial was designed and implemented in partnership with national, district and local health officials of the Malian Ministry of Health. The primary research questions and outcome measures for the trial were also chosen in consultation with the Ministry of Health to answer questions of key concern to government partners: (1) informing the design of the national strategic plan for integrated community case management scale-up, and (2) identifying whether the intervention is equitable, and (3) cost-effective and affordable at scale. The trial implementing team sought community consultation and permission prior to launching the intervention in meetings with representatives of the villages in the study area, including village chiefs and their advisories, politico-administrative authorities, religious leaders, and representatives of women’s and youth associations. These representatives in turn communicated with community members via open public meetings. Trial findings have been disseminated via workshops at all levels of local, regional, and national representation.

