## Supplementary material for "Community Health Worker Deployment, Home Visits, and Child Survival: Experimental Evidence per Population Served per CHW": Online Appendix

#### Appendix S1. Construction of population-to-CHW ratios

Population-to-CHW ratios were constructed as follows. Administrative data from Muso were used to measure CHW staffing levels. These records provided the number of CHWs assigned to each cluster throughout the trial period. Since baseline household surveys achieved near-census coverage of the study population, cluster-level population was calculated by aggregating all individuals enumerated in the baseline household rosters. Then, population-to-CHW (and household-to-CHW) ratios were defined as the baseline population (and number of households in each cluster) divided by the number of CHWs assigned to that cluster. One source of variation was differences in baseline population: the setting is such that village-clusters are often densely populated and separated from each other geographically, resulting in large variation in village-cluster population across the study sites. Additionally, prior to the baseline survey, Muso used pre-baseline population estimates that were projected from national estimates to determine the number of CHWs assigned to each cluster, targeting a population-to-CHW ratio of approximately 700:1 in line with Mali’s Ministry of Health policy. However, differences between these pre-baseline population estimates and the true baseline population—measured in a subsequent high-fidelity baseline census—created variation in realized population per CHW. As a result, clusters with comparable measured baseline populations sometimes received different numbers of CHWs. Thus, the realized population served by CHWs is not perfectly predicted by baseline population size, strengthening the empirical strategy by improving the ability to estimate heterogeneous treatment effects by population-to-CHW ratio. Figure S1 shows that the relationship between baseline population and CHW assignment is not a strict step function but exhibits partial overlap, showing that the population-to-CHW ratio is not perfectly predicted by baseline population.

**Figure S1:** Number of community health workers assigned to each village-cluster by baseline population, Mali, ProCCM Trial, 2017–2020.

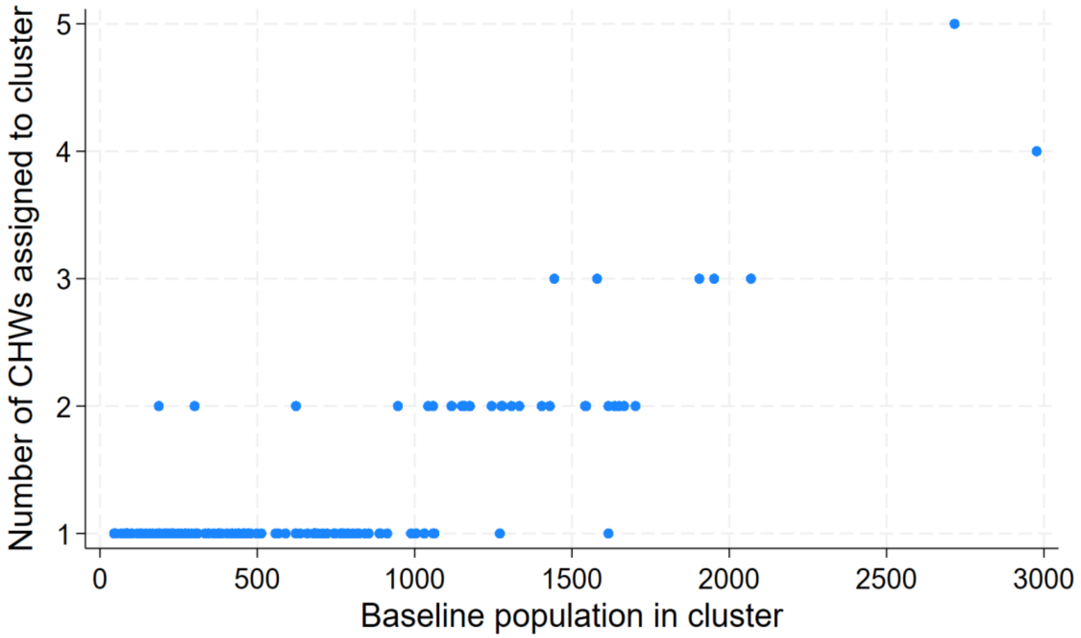

*Each point represents one village-cluster. Baseline population was measured using the household census conducted before trial implementation. CHW: community health worker.

#### Appendix S2. Diagnostic analyses of baseline population size

To assess whether the main heterogeneity results reflect population size rather than the population-to-CHW ratio, we estimated analogous models using cutoffs in baseline cluster population size. Cutoffs ranged from 400 to 1900 people per cluster. All regression models used robust standard errors clustered at the village-cluster level to account for correlation among observations within the unit of randomization. Results are reported as IRRs with 95% confidence intervals.

In contrast to the population-to-CHW ratio analyses, we found no statistically significant treatment heterogeneity across any baseline population cutoff. Although mortality differed above the lowest cutoff in control clusters, interaction terms between proactive home visits and baseline population cutoffs were consistently close to one and not statistically significant. These results suggest that the observed heterogeneity is specific to the population served per CHW rather than underlying differences in community size.

**Table S1:** Effects of proactive home visits (intervention) by cluster baseline population.

| VARIABLES | ≥400 pop | ≥700 pop | ≥1000 pop | ≥1300 pop | ≥1600 pop | ≥1900 pop |
| --- | --- | --- | --- | --- | --- | --- |
| **Intervention** | 1.23 | 0.98 | 1.00 | 0.95 | 1.00 | 1.05 |
| | (0.87-1.75) | (0.78-1.21) | (0.82-1.21) | (0.81-1.12) | (0.84-1.18) | (0.89-1.23) |
| **Above Cutoff** | 1.47** | 0.91 | 0.95 | 0.90 | 0.91 | 1.18 |
| | (1.09-1.98) | (0.73-1.13) | (0.75-1.20) | (0.68-1.19) | (0.68-1.21) | (0.88-1.59) |
| **Intervention x Above Cutoff** | 0.82 | 1.07 | 1.06 | 1.25 | 1.12 | 0.87 |
| | (0.56-1.21) | (0.80-1.43) | (0.79-1.44) | (0.90-1.73) | (0.80-1.55) | (0.64-1.19) |
| **Observations** | 635,644 | 635,644 | 635,644 | 635,644 | 635,644 | 635,644 |
| **Share above cutoff** | 88.8% | 72.3% | 53.8% | 34.9% | 22.3% | 11.9% |

*Table reports a Poisson regression of under-five mortality on listed variables with coefficients reported as incidence rate ratios (IRRs) with 95% confidence intervals. Thus coefficients>1 indicate a higher rate of under-five mortality if the indicator=1 relative to indicator=0, and vice versa. Column headings indicate the absolute population cutoff used to define the above-threshold group. Intervention is an indicator=1 if the cluster randomly received proactive case detection home visits, and =0 if received fixed-site village-based care. Above Cutoff is an indicator=1 if the cluster is at or above the cutoff in the column heading, and =0 otherwise. Their product Intervention x Above Cutoff is the interaction term. All regressions include controls for child age, sex and household distance to the nearest primary health centre and estimate robust standard errors clustered at village level, following the primary trial specification. Significance: *** $p<0.01$, ** $p<0.05$, * $p<0.1$.

#### Appendix S3. Robustness analyses

Robustness analyses assessed sensitivity of the primary population-to-CHW cutoff models to alternative specifications and sample restrictions. First, we estimated the per-protocol analysis defined in the original trial, which defined adherence as the household receiving at least two CHW home visits in the preceding month in the intervention arm and no CHW home visits in the preceding month in the control arm, and used stabilized inverse probability weights for protocol deviation. Second, we re-estimated the primary models after excluding highly populated clusters assigned more than three CHWs or unusually large population-to-CHW ratios. All regression models used robust standard errors clustered at the village-cluster level to account for correlation among observations within the unit of randomization. Results are reported as IRRs with 95% confidence intervals and support the robustness of the primary models.

**Table S2:** Robustness of Heterogenous Effects of Proactive Home Visits at Cutoff of 900 Population-to-CHW Ratio.

| Variable | Full Sample | | Excludes 2 clusters with >3 CHWs & pop>2500 | | Excludes 2 clusters with pop-to-chw ratio>1200 | |
|---|---|---|---|---|---|---|
| | **Intention to treat** | **Per protocol** | **Intention to treat** | **Per protocol** | **Intention to treat** | **Per protocol** |
| **Intervention** | 1.05 | 1.03 | 1.06 | 1.04 | 1.04 | 1.02 |
| | (0.89-1.22) | (0.87-1.21) | (0.90-1.25) | (0.87-1.24) | (0.89-1.22) | (0.87-1.21) |
| **Above Cutoff** | 1.31** | 1.31** | 1.33** | 1.33** | 1.31** | 1.31** |
| | (1.03-1.67) | (1.03-1.68) | (1.05-1.70) | (1.05-1.70) | (1.03-1.67) | (1.03-1.67) |
| **Intervention x Above Cutoff** | 0.72* | 0.74 | 0.71* | 0.73* | 0.60** | 0.64* |
| | (0.51-1.03) | (0.52-1.06) | (0.50-1.01) | (0.51-1.05) | (0.39-0.92) | (0.40-1.04) |
| **Observations** | 635,644 | 635,644 | 595,223 | 595,223 | 615,788 | 615,788 |
| **Share above cutoff** | 9.6% | 9.6% | 10.2% | 10.2% | 6.6% | 6.6% |

*Table reports a Poisson regression of under-five mortality on listed variables with coefficients reported as incidence rate ratios (IRRs) with 95% confidence intervals. Alternate samples check the robustness of the heterogenous result to excluding outlier clusters: columns (1)-(2) use the full sample as in the main text, columns (3)-(4) excludes the two most populated clusters that were assigned more than 3 CHWs, and columns (5)-(6) excludes the two clusters with a population-to-CHW (pop-to-CHW) ratio greater than 1200. Alternating columns tests robustness to a secondary pre-specified specification: intention to treat is the pre-specified primary specification used in the main text; per protocol specification is a pre-specified secondary specification estimated with stabilized inverse probability of treatment weights. Thus coefficients>1 indicate a higher rate of under-five mortality if the indicator=1 relative to indicator=0, and vice versa. Intervention is an indicator=1 if the cluster randomly received proactive case detection home visits, and =0 if received fixed-site village-based care. Above Cutoff is an indicator=1 if the cluster is at or above the cutoff in the column heading, and =0 otherwise. Their product Intervention x Above Cutoff is the interaction term. All regressions include controls for child age, sex and household distance to the nearest primary health centre and estimate robust standard errors clustered at village level, following the primary trial specification. Significance: *** $p<0.01$, ** $p<0.05$, * $p<0.1$.

**Table S3:** Robustness of Heterogenous Effects of Proactive Home Visits at Cutoff of 140 Households-to-CHW Ratio.

| Variable | Full Sample | | Excludes 2 clusters with >3 CHWs & pop>2500 | | Excludes 2 clusters with pop-to-chw ratio>1200 | |
|---|---|---|---|---|---|---|
| | **Intention to treat** | **Per protocol** | **Intention to treat** | **Per protocol** | **Intention to treat** | **Per protocol** |
| **Intervention** | 1.06 | 1.04 | 1.08 | 1.06 | 1.06 | 1.04 |
| | (0.91-1.24) | (0.89-1.23) | (0.91-1.27) | (0.89-1.26) | (0.91-1.24) | (0.88-1.23) |
| **Above Cutoff** | 1.31** | 1.31** | 1.33** | 1.33** | 1.31** | 1.31** |
| | (1.03-1.67) | (1.03-1.68) | (1.05-1.70) | (1.04-1.70) | (1.03-1.67) | (1.03-1.67) |
| **Intervention x Above Cutoff** | 0.67** | 0.67** | 0.65** | 0.66** | 0.53*** | 0.56** |
| | (0.46-0.97) | (0.46-0.99) | (0.45-0.95) | (0.45-0.98) | (0.34-0.83) | (0.34-0.92) |
| **Observations** | 635,644 | 635,644 | 595,223 | 595,223 | 615,788 | 615,788 |
| **Share above cutoff** | 10.5% | 10.5% | 11.2% | 11.2% | 7.6% | 7.6% |

*Table reports a Poisson regression of under-five mortality on listed variables with coefficients reported as incidence rate ratios (IRRs) with 95% confidence intervals. Alternate samples check the robustness of the heterogenous result to excluding outlier clusters: columns (1)-(2) use the full sample as in the main text, columns (3)-(4) excludes the two most populated clusters that were assigned more than 3 CHWs, and columns (5)-(6) excludes the two clusters with a population-to-CHW (pop-to-CHW) ratio greater than 1200. Alternating columns tests robustness to a secondary pre-specified specification: intention to treat is the pre-specified primary specification used in the main text; per protocol specification is a pre-specified secondary specification estimated with stabilized inverse probability of treatment weights. Thus coefficients>1 indicate a higher rate of under-five mortality if the indicator=1 relative to indicator=0, and vice versa. Intervention is an indicator=1 if the cluster randomly received proactive case detection home visits, and =0 if received fixed-site village-based care. Above Cutoff is an indicator=1 if the cluster is at or above the cutoff in the column heading, and =0 otherwise. Their product Intervention x Above Cutoff is the interaction term. All regressions include controls for child age, sex and household distance to the nearest primary health centre and estimate robust standard errors clustered at village level, following the primary trial specification. Significance: *** $p<0.01$, ** $p<0.05$, * $p<0.1$.

**Table S4:** Robustness of Heterogenous Effects of Proactive Home Visits at Cutoff of 1,900 Baseline Population.

| **Variable** | **Full Sample** | | **Excludes 2 clusters with >3 CHWs & pop>2500** | | **Excludes 2 clusters with pop-to-chw ratio>1200** | |
|---|---|---|---|---|---|---|
| | **Intention to treat** | **Per protocol** | **Intention to treat** | **Per protocol** | **Intention to treat** | **Per protocol** |
| **Intervention** | 1.05 | 1.03 | 1.05 | 1.03 | 1.03 | 1.02 |
| | (0.89-1.23) | (0.87-1.22) | (0.89-1.23) | (0.87-1.22) | (0.87-1.21) | (0.85-1.21) |
| **Above Cutoff** | 1.18 | 1.18 | 1.18 | 1.18 | 1.19 | 1.18 |
| | (0.88-1.59) | (0.87-1.59) | (0.69-2.03) | (0.69-2.03) | (0.88-1.59) | (0.88-1.59) |
| **Intervention x Above Cutoff** | 0.87 | 0.87 | 0.91 | 0.88 | 0.88 | 0.88 |
| | (0.64-1.19) | (0.64-1.19) | (0.53-1.58) | (0.51-1.53) | (0.65-1.21) | (0.65-1.20) |
| **Observations** | 635,644 | 635,644 | 595,223 | 595,223 | 615,788 | 615,788 |
| **Share above cutoff** | 11.9% | 11.9% | 5.9% | 5.9% | 12.3% | 12.3% |

*Table reports a Poisson regression of under-five mortality on listed variables with coefficients reported as incidence rate ratios (IRRs) with 95% confidence intervals. Alternate samples check the robustness of the heterogenous result to excluding outlier clusters: columns (1)-(2) use the full sample as in the main text, columns (3)-(4) excludes the two most populated clusters that were assigned more than 3 CHWs, and columns (5)-(6) excludes the two clusters with a population-to-CHW (pop-to-CHW) ratio greater than 1200. Alternating columns tests robustness to a secondary pre-specified specification: intention to treat is the pre-specified primary specification used in the main text; per protocol specification is a pre-specified secondary specification estimated with stabilized inverse probability of treatment weights. Thus coefficients>1 indicate a higher rate of under-five mortality if the indicator=1 relative to indicator=0, and vice versa. Intervention is an indicator=1 if the cluster randomly received proactive case detection home visits, and =0 if received fixed-site village-based care. Above Cutoff is an indicator=1 if the cluster is at or above the cutoff in the column heading, and =0 otherwise. Their product Intervention x Above Cutoff is the interaction term. All regressions include controls for child age, sex and household distance to the nearest primary health centre and estimate robust standard errors clustered at village level, following the primary trial specification. Significance: *** $p<0.01$, ** $p<0.05$, * $p<0.1$.

**Table S5:** Effects of Proactive Home Visits interacted with linear and quadratic measures of cluster’s population-to-CHW ratio, households-to-CHW ratio and baseline population.

| Variable | No interactions | Linear interaction with population | Quadratic interaction with population | Linear interaction with pop per CHW | Quadratic interaction with pop per CHW | Linear interaction with hhs per CHW | Quadratic interaction with hhs per CHW |
| --- | --- | --- | --- | --- | --- | --- | --- |
| **Intervention** | 1.02 | 1.00 | 0.87 | 1.03 | 1.18 | 1.09 | 1.02 |
| | (0.88-1.19) | (0.78-1.27) | (0.58-1.31) | (0.72-1.47) | (0.62-2.26) | (0.75-1.58) | (0.56-1.87) |
| **Pop** | | 1.00 | 1.00 | | | | |
| | | (1.00-1.00) | (1.00-1.00) | | | | |
| **Intervention x Pop** | | 1.00 | 1.00 | | | | |
| | | (1.00-1.00) | (1.00-1.00) | | | | |
| **Pop^2** | | | 1.00 | | | | |
| | | | (1.00-1.00) | | | | |
| **Intervention x Pop^2** | | | 1.00 | | | | |
| | | | (1.00-1.00) | | | | |
| **Pop:CHW** | | | | 1.00 | 1.00 | | |
| | | | | (1.00-1.00) | (1.00-1.00) | | |
| **Intervention x Pop:CHW** | | | | 1.00 | 1.00 | | |
| | | | | (1.00-1.00) | (1.00-1.00) | | |
| **Pop:CHW^2** | | | | | 1.00 | | |
| | | | | | (1.00-1.00) | | |
| **Intervention x Pop:CHW^2** | | | | | 1.00 | | |
| | | | | | (1.00-1.00) | | |
| **Hhs:CHW** | | | | | | 1.00 | 1.00 |
| | | | | | | (1.00-1.00) | (0.99-1.01) |
| **Intervention x Hhs:CHW** | | | | | | 1.00 | 1.00 |
| | | | | | | (1.00-1.00) | (0.99-1.01) |
| **Hhs:CHW^2** | | | | | | | 1.00 |
| | | | | | | | (1.00-1.00) |
| **Intervention x Hhs:CHW^2** | | | | | | | 1.00 |
| | | | | | | | (1.00-1.00) |
| **Observations** | 635,644 | 635,644 | 635,644 | 635,644 | 635,644 | 635,644 | 635,644 |

*Table reports a Poisson regression of under-five mortality on listed variables with coefficients reported in incidence rate ratios (IRRs). Intervention is an indicator=1 if the cluster randomly received proactive case detection home visits, and =0 if received fixed-site village-based care. Population is a cluster’s baseline population (Pop), Pop:CHW is the cluster’s population-to-CHW ratio, and Hhs:CHW is the cluster’s households to CHW ratio. All regressions include controls for child age, sex and household distance to the nearest primary health centre and estimate robust standard errors clustered at village level, following the primary trial specification. Significance: *** $p<0.01$, ** $p<0.05$, * $p<0.1$.

### Appendix S4. Incremental cost-effectiveness ratio (ICER) details

We calculated two illustrative incremental cost-effectiveness ratios (ICERs) for proactive home visits relative to fixed-site village CHW care in clusters with ≥900 people per CHW. Both calculations use trial costing estimates from Lin et al. (manuscript under review, 2026), which estimate that proactive home visits cost US$1.72 more per participant-year than fixed-site village CHW care. Both calculations also use the estimated mortality reduction from the main heterogeneity analysis: 3.83 fewer under-five deaths per 1000 child-years, equivalent to 0.00383 deaths averted per under-five child-year.

In the first scenario, we apply the incremental cost per participant-year to under-five child-years. This scenario can be interpreted as considering only the incremental costs and mortality benefits attributed to children under five, abstracting from both costs and benefits accruing to older age groups. The ICER is therefore US$1.72 divided by 0.00383 deaths averted per under-five child-year, or approximately US$450 per under-five death averted. This estimate is interpretable as an allocated-cost ICER for the under-five mortality endpoint.

In the second scenario, we apply incremental costs to the full population served while counting only under-five mortality benefits. This provides a more conservative programme-cost estimate because proactive home visits were delivered as a population-level CHW service rather than an intervention targeted only to children under five. Children under five accounted for 18.2% of active participant-year observations across survey rounds. Scaling the incremental cost by the inverse of this share gives an implied cost of US$9.45 per under-five child-year. Dividing US$9.45 by 0.00383 deaths averted per under-five child-year gives an ICER of approximately US$2,470 per under-five death averted.

Since costing data are averaged across all trial participants and clusters while the mortality estimate applies specifically to under-five children in high population-to-CHW ratio clusters, both scenarios assume that incremental costs are similar across age groups and cluster types. The second scenario is intentionally conservative because it includes incremental costs for the full population served but excludes potential benefits for other age groups and outcomes.

### Appendix S5. Study trial baseline data and participant flow diagram

#### Table S6. Individual-level characteristics in the intervention and control arms at trial baseline.

| | Intervention arm (N=10,196) | | Control arm (N=9,585) | | Total (N=19,781) | |
|---|---|---|---|---|---|---|
| | **N** | **%** | **N** | **%** | **N** | **%** |
| Number of households | 5,267 | 50.83 | 5,097 | 49.17 | 10,366 | 100.0 |
| Median number of children under 5 per household (SD) | 2.57 (1.38) | | 2.48 (1.30) | | 2.53 (1.34) | |
| Child age | | | | | | |
| 0-5 months | 1,297 | 12.72 | 1,179 | 12.30 | 2,476 | 12.52 |
| 6-11 months | 1,002 | 9.83 | 1,013 | 10.57 | 2,015 | 10.19 |
| 12-23 months | 2,000 | 19.62 | 1,884 | 19.66 | 3,884 | 19.64 |
| 24-35 months | 2,006 | 19.67 | 1,893 | 19.75 | 3,899 | 19.71 |
| 36-59 months | 3,891 | 38.16 | 3,616 | 37.73 | 7,507 | 37.95 |
| Child sex | | | | | | |
| Male | 5,159 | 50.60 | 4,881 | 50.92 | 10,040 | 50.76 |
| Female | 5,037 | 49.40 | 4,704 | 49.08 | 9,741 | 49.24 |
| Median household size (SD) | 9.97 (4.73) | | 9.78 (4.76) | | 9.88 (4.75) | |
| Mother has attended any school | 599 | 6.29 | 682 | 7.68 | 1,281 | 6.96 |
| Mother’s marital status | | | | | | |
| Married, monogamous | 5,398 | 52.94 | 5,173 | 53.97 | 10,571 | 53.44 |
| Married, polygynous | 4,574 | 44.86 | 4,208 | 43.90 | 8,782 | 44.40 |
| Never married, widowed, or divorced | 104 | 1.02 | 98 | 1.02 | 202 | 1.02 |
| Missing | 120 | 1.18 | 106 | 1.11 | 226 | 1.14 |
| Household wealth | | | | | | |
| Poorest | 1,758 | 17.24 | 1,515 | 15.81 | 3,273 | 16.55 |
| Poor | 1,835 | 18.00 | 1,905 | 19.87 | 3,740 | 18.91 |
| Middle | 2,039 | 20.00 | 1,966 | 20.51 | 4,005 | 20.25 |
| Rich | 2,175 | 21.33 | 2,125 | 22.17 | 4,300 | 21.74 |
| Richest | 2,389 | 23.43 | 2,074 | 21.64 | 4,463 | 22.56 |
| Cluster distance to health facility (km) | | | | | | |
| <=5 km | 4,175 | 40.95 | 4,582 | 47.80 | 8,7957 | 44.27 |
| > 5 km | 6,021 | 59.05 | 5,003 | 52.20 | 11,024 | 55.73 |
| Cluster population at baseline | | | | | | |
| <700 | 2,873 | 28.18 | 3,287 | 34.29 | 6,160 | 31.14 |
| 700+ | 7,323 | 71.82 | 6,298 | 65.71 | 13,621 | 68.86 |

**Figure S2. Flow diagram of enrollment, randomization, and treatment.**

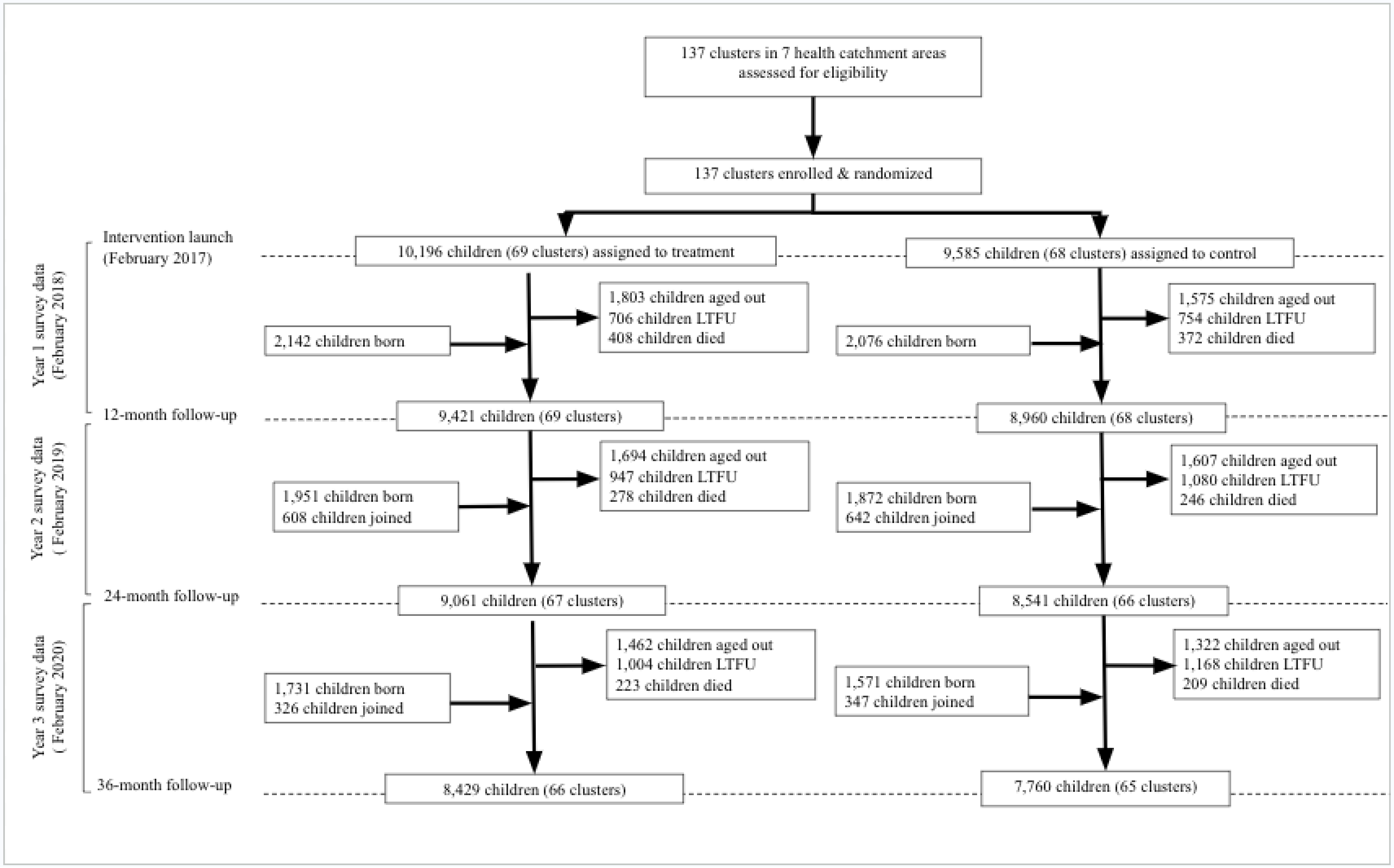
